# A Novel Attention-Based Mixture-of-Experts Framework for Multi-Omics Data Integration

**DOI:** 10.64898/2026.12.14.26370418

**Authors:** Elçin Güveyi, Zeyneb Kurt, Hamza Osman İlhan

## Abstract

Coronary artery disease (CAD) is one of the leading causes of death worldwide. We developed an attention-based deep network with a mixture-of-experts (MoE) architecture, called MiSE-NET, to identify CAD-related genes driven by genomic variants, single nucleotide polymorphisms (SNPs).The data used to train the neural network were curated from three different sources: CAD-associated Genome wide association studies (GWAS), relevant tissues expression quantitative trait loci (eQTL), and microarray data. In our multi-omics integration, eQTL signals were used as weights to generate gene-SNP pairs with weighted expression values. These features were used to classify CAD and healthy samples and to identify the most discriminative features related to CAD. MiSE-NET combines a one-dimensional convolutional neural network(1D CNN) with squeeze-and-excitation (SE) attention blocks and a modified mixture-of-experts (MoE) architecture to improve classification performance. This hybrid architecture provides a novel deep learning approach for multi-omics analysis. MiSE-NET outperformed the state-of-the-art methods, Support Vector Machine(SVM), Multilayer Perceptron(MLP), and TabNet, achieving an accuracy of 98.29% on the independent test data. Feature importance analysis identified 55 gene-SNP features mapping to 20 distinct genes. CCND2, PTPN11, MRAS, and PDE5A were among the top-ranked genes and have previously been associated with CAD or related cardiovascular processes. On the other hand, the prioritization of SSR3, PRKAR1A, and ANP32E highlights them as potential, novel candidates, requiring further experimental validation. Another important contribution of the proposed model to the knowledge is the identification of unexplored gene-SNP relationships. While rs12893887, rs57812455, rs10176176, and rs28451064 have previously been linked to CAD or myocardial infarction, their relationships with CCND2, PTPN11, SSR3, and MRAS, respectively, were newly identified by MiSE-NET. By combining deep neural networks with a specific gene-SNP feature preparation strategy, MiSE-NET provides a new approach to multi-omics data integration and disease classification.

## 1. Introduction

Coronary artery disease is the leading cause of mortality worldwide, responsible for an estimated 9.5 million deaths in 2023, which is about 16% of the global total [1]. The coronary arteries, which branch off from the aorta, are specialized vessels responsible for supplying oxygen-rich blood to the heart muscle. Narrowing or blockage of these arteries due to various factors reduces blood flow to the heart, thereby leading to the development of CAD. Classified as a subtype of cardiovascular diseases, CAD includes 12 sub-traits such as myocardial ischemia and coronary atherosclerosis [2].

The development of coronary artery disease (CAD) is associated with multiple risk factors, including genetic heritability, a stressful lifestyle, diabetes, unhealthy dietary habits, obesity, alcohol consumption, and smoking [3]. In addition, following the global COVID-19 pandemic, a condition referred to as “Long COVID”, characterized by the emergence of new symptoms three months after infection that persist for at least two months, has also been reported to trigger the cardiovascular diseases [4].

Considering the high prevalence of cardiovascular diseases and their substantial economic burden on both individuals and healthcare systems, the importance of the studies aimed at understanding the underlying genetic mechanisms of the disease has increased significantly.

Genome-wide association studies (GWAS) have identified almost 300 loci associated with coronary artery disease (CAD) and over 1000 loci associated with its risk factors such as type 2 diabetes, blood pressure [5]. GWAS aim to uncover relationships between single nucleotide polymorphisms (SNP) within these loci and the given disease. However, the regulatory mechanisms driven by these polymorphisms remain largely unclear. Since most SNPs are located in non-coding regions of the genome, identifying the disease-related genes regulated by those SNPs still remains a challenge.

Although the common assumption is to associate a disease with the gene closest to the SNP locus, several studies have shown that this approach is not always accurate in practice, highlighting the necessity of integrating gene expression data into the analysis [6].

Expression quantitative trait loci (eQTL) signals represent statistical associations between genetic variants and changes in gene expression levels [7]. To prioritize genes for specific traits, transcriptome-wide association studies (TWAS) have emerged by evaluating GWAS and eQTL signals together [8]. One of the well-known integration studies, PrediXcan [9], leverages pre-trained ElasticNet models to estimate gene expression weights from GWAS data and tests the association between predicted expression levels and disease phenotypes. While PrediXcan is applied to individual-level data, Summary-PrediXcan (S-PrediXcan) [10] uses the GWAS summary statistics with the same approach.

Further studies have been conducted to improve the performance of PrediXcan. Xu et al. [11] introduced a method called aSPU (adaptive sum of powered score), which employs both sums and sums of squares of weighted SNP scores, extending the weighted sum approach used in PrediXcan. Another study adapted PrediXcan to single-cell data and introduced scPrediXcan, which predicts cell-type-specific gene expression and identifies gene-disease associations at the cell-type level [12]. They integrated a four-layer MLP model into the PrediXcan pipeline to predict cell type-specific gene expression levels.

There are several GWAS and eQTL integration studies that aim to uncover genes and their regulatory mechanisms related to the development of CAD. Using the Sherlock Bayesian method, Zhong et al. [13] predicted genes highly associated with CAD by integrating GWAS and QTL signals. They performed differential gene expression (DGE) analysis on a CAD gene expression dataset to validate the identified genes, resulting in three genes showing significant differential expression between CAD patients and controls: *CHCHD1*, *TUBG1*, and *LY6G6C*. The study by Miller et al. [14] demonstrated that CAD risk-associated SNPs can affect disease susceptibility by altering gene regulation in the arterial wall. One of the other integrative genomics framework, Mergeomics [15], applies a Chi-squared test-based analysis, combines GWAS signals with gene expression, gene networks, and known biological mechanisms through a two-step procedure consisting of Marker Set Enrichment Analysis (MSEA) to identify disease-associated pathways, followed by a Key Driver Analysis (KDA) to detect regulatory genes that control these disease-related networks.

To the best of our knowledge, there is currently no method that uses deep learning as the basis to integrate and analyze GWAS and eQTL data to identify disease-specific genes. Unlike the integration tools based on statistical methods commonly used in the literature, our study aimed to achieve promising results by leveraging the power of deep learning algorithms. Using the pipeline that we developed, we can distinguish coronary artery disease (CAD) patients from healthy individuals with high accuracy, while also identifying significant genes that are predicted to be discriminative in this classification task. We can also identify the SNPs associated with the regulation of these genes, enabling the identification of gene-SNP pairs rather than only detecting genes. We conducted a comprehensive multi-omics analysis by using information derived from disease-associated GWAS and relevant tissue eQTLs to assign weights to features in the transcriptomic dataset. The detailed framework of our proposed model, Multiomics Integration and Mixture of SE Experts Network (MiSE-NET), is described in the Methods section, including its unique gene weight-assignment procedure and classification task.

## 2. Materials and methods

### 2.1 Dataset description

#### GWAS summary statistics

GWAS summary statistics were obtained from the GWAS Catalog [2] and the CARDIoGRAMplusC4D consortium [16]. The data obtained from these databases include information about single nucleotide polymorphisms (SNPs), such as chromosome locations and association p-values of the SNPs related to coronary artery disease (CAD). In this study, SNPs with association p-values ≤ 1 × 10⁻□ were selected to capture disease-associated variants. By applying a higher, suggestive, p-value threshold than the conventional genome-wide significance level (5 × 10⁻□), we were able to capture a wider range of GWAS signals that may contribute to the unexplained heritability of CAD. In total, 2,755 unique CAD-associated SNPs were collected from both databases for downstream analyses.

#### eQTL summary statistics

The eQTL summary statistics were obtained from two widely used resources, GTEx [17] and STARNET [18]. The GTEx project provides publicly available eQTL summary statistics across 42 tissue types. Given the tissue-specific nature of eQTL regulation, we selected tissues with direct biological relevance to CAD from GTEx_v8 database, including *Artery_Aorta*, *Artery_Coronary*, *Artery_Tibial*, *Heart_Atrial_Appendage*, and *Heart_Left_Ventricle*.

STARNET was the other eQTL source used in this study and contains eQTL information from seven tissue types, including the atherosclerotic aortic root (AOR). As STARNET reports gene–SNP relationships in the form of network modules, we specifically extracted the AOR-related modules and their eQTL associations. After integrating the GTEx and STARNET resources, a total of 125,080 gene–SNP associations with corresponding significance values were obtained for downstream analyses.

#### Microarray datasets

Transcriptomic datasets were retrieved from the Gene Expression Omnibus (GEO) [19] repository by querying the terms “coronary artery disease” and “cardiovascular disease”, and filtering for “homo sapiens” microarray studies derived from heart tissue. Following a comprehensive screening process, five microarray datasets generated on the Affymetrix platform were selected for analysis, as summarized in Table 1.

**Table 1.** Microarray datasets of heart tissue.

| **GEO ID** | **Case** | **Control** | **Total** | **Tissue** | **GPL** |
|---|---|---|---|---|---|
| GSE26887 [20] | 19 | 5 | 24 | left ventricle | GPL6244 |
| GSE42955 [21] | 24 | 5 | 29 | heart | GPL6244 |
| GSE57338 [22] | 177 | 136 | 313 | heart left ventricle | GPL11532 |
| GSE5406 [23] | 194 | 16 | 210 | left ventricular myocardium | GPL96 |
| GSE67492 [24] | 4 | 2 | 6 | heart right ventricular wall | GPL6244 |
|  | **418** | **164** | **582** |  |  |

The transcriptomic datasets were integrated to construct a unified expression matrix. Since these datasets were generated under different experimental conditions, batch effect correction was performed using the *removeBatchEffect* function of the limma package [25] in R language. After normalization and merging by common gene symbols, the final expression matrix consists of 582 samples and 11,756 genes.

### 2.2 Feature representation

To the best of our knowledge, this is the first study that constructs a biologically weighted cartesian SNP–gene feature embedding by crossing genomic (SNPs) with transcriptomic data (genes) for the deep learning input space. By following the steps below, we integrated GWAS and eQTL signals with the gene expression levels to create a weighted gene-SNP feature representation.

The eQTL studies apply a false discovery rate (FDR) threshold of ≤0.05 to identify genes with significant eQTLs. We applied a negative logarithmic transformation to eQTL nominal p-values to assign weights to these genes. In this way, the negative exponents of the p-value were converted into a positive weight for the corresponding gene-SNP pair. This weight was then used to scale the gene expression value in the final dataset. If no nominal eQTL p-value was available for a given gene-SNP pair, the weight was set to 1, meaning the gene expression value remained unchanged for this pair.

First, a subset of candidate SNPs (*S*) which represent CAD-associated genetic variants was selected from the GWAS summary statistics by applying a threshold to the p-values (*p*):

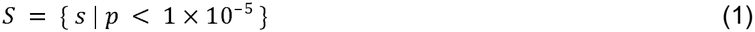

Next, eQTL data were used to map each SNP to its associated genes, yielding a set of genes (*G*). Let *Ɛ* denote the list of all gene-SNP pairs with an FDR<0.05 reported in the eQTL database.

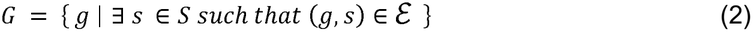

Only genes with available expression values were retained from the merged microarray data (|*G*| = 63). The final feature space was constructed as the cartesian product of these genes with the SNPs in S:

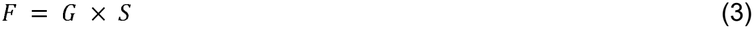

Each feature corresponds to a specific gene-SNP pair. For each gene-SNP pair, the weight was defined using the eQTL nominal p-value. Let *p* denotes the associated p-value of the gene-SNP pair from eQTL signals, the weight of the input feature computed as:

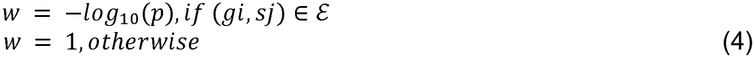

Where E⁽ⁿ⁾(g□) denotes the expression level of gene g in the n-th sample, the weighted expression value for the n-th sample was computed as:

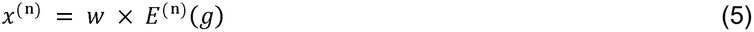

Unlike conventional SNP-gene integration approaches, our framework allows the model to prioritize regulatory genetic effects rather than relying solely on expression-driven signals. In this way, functional genetic effects are directly encoded into the learning representation.

### 2.3 MiSE-NET architecture

We propose MiSE-NET (Multi-omics Integration and Mixture of SE Experts Network), a novel MoE-driven attention-based deep learning architecture for integrative SNP–gene expression modeling. As illustrated in Fig. 1, the proposed framework aims to accurately classify case and control samples using integrated multi-omics data while uncovering disease-related genes driven by disease-associated GWAS signals. It also identifies previously unreported gene-SNP relationships and potential regulatory links.

**Fig. 1.**
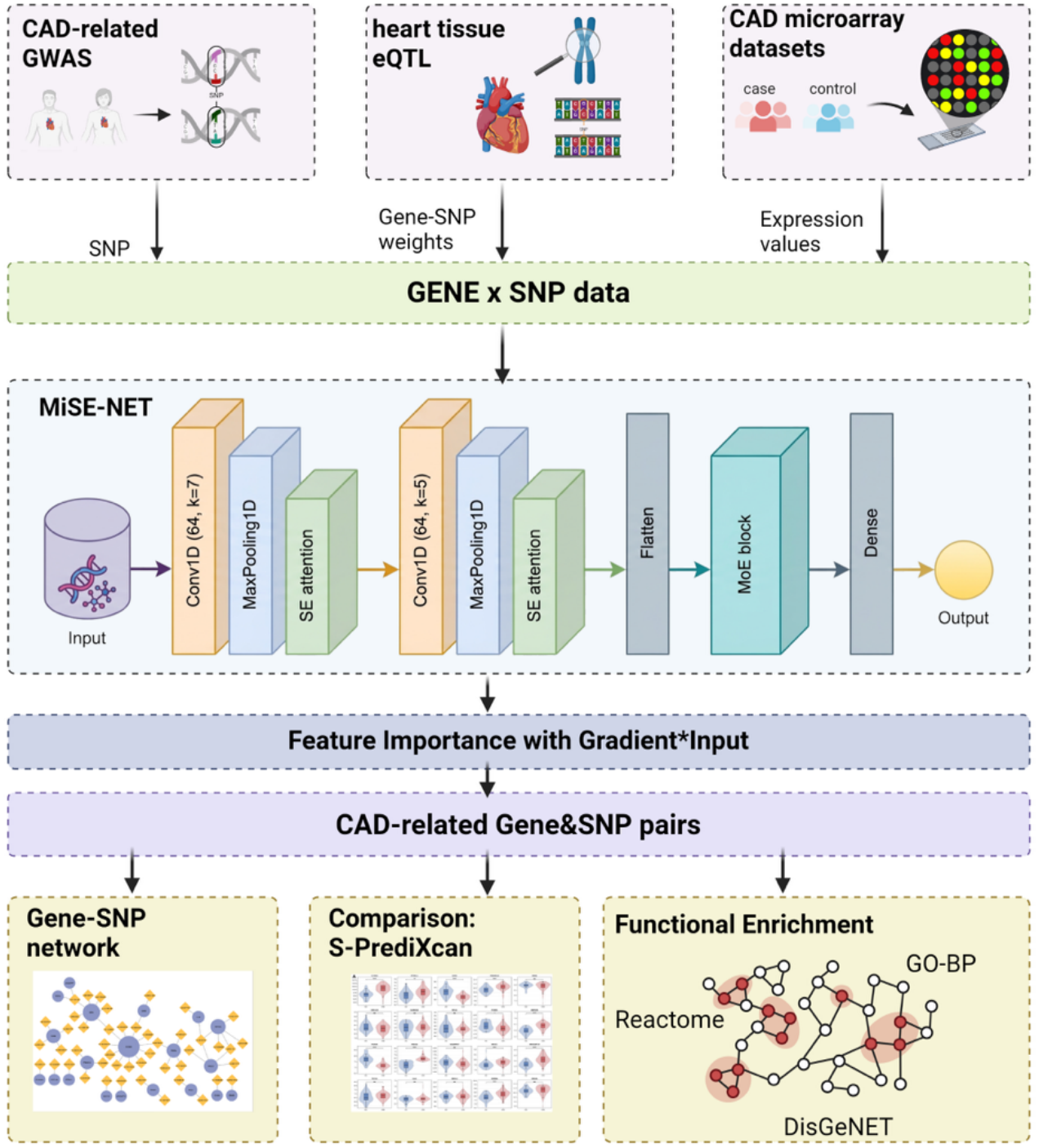
Overall study design.

The deep neural network consists of one-dimensional convolutional layers, squeeze-and-excitation (SE) blocks, and a mixture-of-experts (MoE) architecture, in which each expert also contains its own SE block. This hybrid architecture improves the classification and feature prioritization capabilities of the neural network. The main components of the proposed model architecture are explained in the following subsections.

#### One-Dimensional convolutional neural network (1D-CNN)

A one-dimensional convolutional neural network (1D CNN) is a deep learning model typically used for one-dimensional sequential data, such as text, time series, and genetic data. The convolutional layer captures relationships between features using filters of a specified length and stride values. Nonlinear relationships are revealed through applying non-linear activation functions between layers. Pooling methods, such as MaxPooling or AveragePooling, are applied to the layers to train the model to recognize the most discriminative features while reducing the dimension. Once these operations have been performed sequentially, the selected features are flattened using the flattening layer. Feeding these features from the fully connected layers to the output layer yields outputs for classification or regression problems.

There are several studies in the literature that employ convolutional layers in classification for genomic data. Mostavi et al. [26] classified 33 different cancer types and normal samples from the TCGA database using three different CNN models, including a 1D-CNN architecture. They achieved a prediction accuracy of 95.5% with 1D-CNN model. In addition, the gradient-based saliency maps applied to the 1D-CNN model outputs enabled identifying marker genes for each cancer type. Afify et al. [27] performed multiclass classification on a brain cancer gene expression dataset using their BO (Bayesian Optimization) + 1D-CNN + RNN (Recurrent Neural Network) model and reported the highest classification accuracy of 100% compared to other studies conducted on the same dataset. Hossain et al. [28] classified cardiovascular disease samples and control subjects based on clinical data. Their proposed CNN-LSTM–based classification model achieved a 1.45% performance improvement over state-of-the-art machine learning methods and MLP.

Our proposed model consists of two 1D CNN blocks with a filter size of 64 and kernel sizes of 7 and 5, respectively. MaxPooling was applied after each CNN layer, and SE blocks were added after the pooling layers. The MoE block was applied after the flattening layer. The ReLU activation function was chosen for the convolutional and dense layers. Since a binary classification was performed, the loss function was binary cross-entropy, and the activation function of the output layer was sigmoid.

#### Squeeze and excitation attention (SE)

Attention mechanisms aim to focus on the most discriminative parts of the input space to improve model performance. They are generally implemented in two principal domains: the spatial domain and the channel domain. The spatial domain considers neighborhood relationships among features (e.g., pixels in an image), whereas the channel domain has been shown to produce more effective results in datasets where features do not have sequential relationships. As we work with biological data, which features have no sequential/temporal relationship, the channel-based Squeeze-and-Excitation (SE) network was preferred in our model. Specifically, when integrated into CNN architectures, as in our study, SE layers highlight the channel-wise important features and enhance overall model performance. When SE was introduced in 2018, it increased ImageNet accuracy by 2.5% compared to the previous year’s benchmark results [29].

The SE network consists of two main stages: squeeze and excitation. In the squeeze stage, Global Average Pooling is applied to generate channel-wise information, compressing each channel into a single numerical descriptor. In the excitation stage, the compressed outputs are processed to generate a weight vector. Finally, the original feature maps are scaled by these learned weights to produce the final output. In practice, two Dense layers follow the Global Average Pooling operation in the SE module. The first layer typically uses a ReLU activation function, while the second one has a sigmoid activation function.

Several studies in the literature have reported that SE blocks improve classification performance [30,31].Since gene expression features are not expected to have spatial or sequential structure, SE mechanisms are suitable for gene expression datasets. In a study investigating low-grade glioma (LGG) detection using a deep learning approach [30], the authors incorporated SE attention into their proposed Gene Attention Ensemble Network (GAENET) and achieved superior performance compared to competing models on gene expression data. Another study, aiming a four-class brain tumor classification using MR images [31] reported improvement in classification performance when SE modules were integrated into a ResNet50V2 + CNN architecture.

In our model, SE layers were integrated after the CNN blocks to enhance the network’s capability to discriminate significant features. Two SE layers were added after the two convolutional layers.

#### Mixture of experts (MoE)

The Mixture of Experts (MoE) approach [32] was developed to achieve higher accuracy and generalization in complex and heterogeneous input data. The main idea behind this method is to partition the problem space into subspaces and assign an expert to each subspace. It combines the outputs of the experts with a gating network by assigning weights to their predictions. In this way, the most suitable experts can be selected for each sample to achieve higher performance.

The MoE provides some advantages, specifically for high-dimensional datasets such as biological data. A single model may not capture the diverse patterns across different samples. MoE enables capturing sample-specific patterns and assigns the best model to each sample. As a result, the risk of overfitting is reduced, and the generalization capability of the model is enhanced [33].

In the proposed model, an MoE layer consisting of four experts was applied after the Flattening layer. As an architectural enhancement to the classical MoE framework, each expert was designed to include its own squeeze-and-excitation (SE) attention block, with the aim of further improving classification performance. The overall structure of the proposed MoE module is illustrated in the Figure 2.

**Fig 2.**
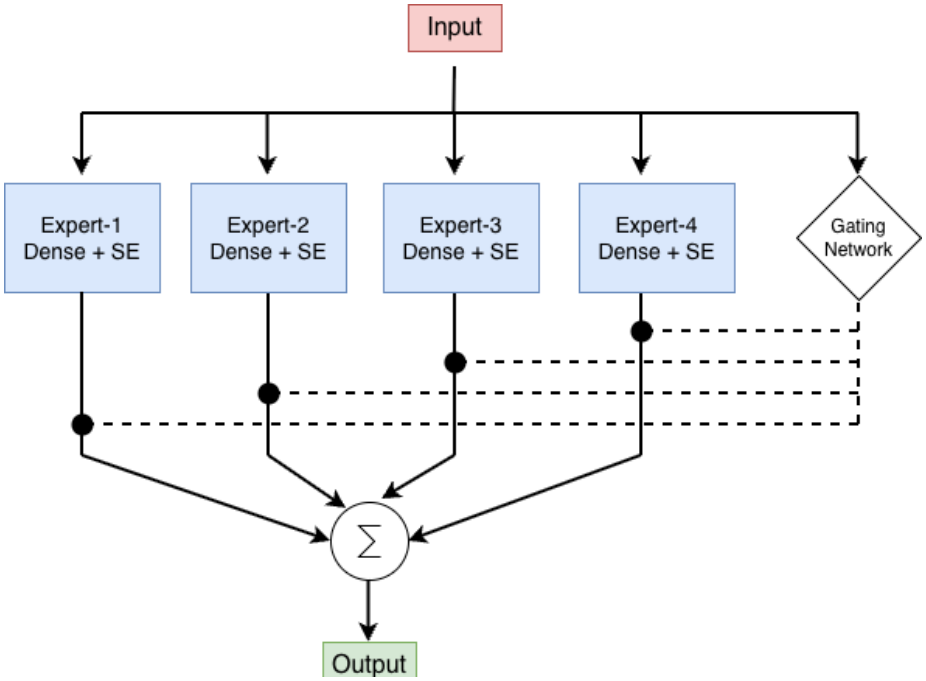
MoE module of the proposed MiSE-NET.

### 2.4 Bayesian optimization

CNN layers include hyperparameters such as kernel size, number of filters, optimizer type, and learning rate, which affect classification performance. To identify an optimal hyperparameter combination, we employed Bayesian optimization [34], which provides an efficient probabilistic search strategy with significantly lower computational cost.

Bayesian optimization identifies the optimal hyperparameters by using a probabilistic model of the classification results. It iteratively selects new parameter configurations based on their expected improvement. This allows the search process to be completed with only a limited number of training runs, as opposed to grid-search.

In datasets with a high number of features and limited sample size, increasing the depth of deep neural networks and the number of convolutional layers may adversely affects model performance [35,36]. Therefore, the model was designed to consist of two convolutional layers. The number of filters ranged from 16 to 64 with a step size of 16 for the first convolutional layer and from 32 to 128 with a step size of 32 for the second convolutional layer. Kernel sizes of 3, 5, and 7 were evaluated for both convolutional layers. The number of dense units ranged from 64 to 256 with a step size of 64.

After Bayesian optimization, we obtained the best hyperparameter configuration with the following values: kernel sizes of 7 and 5 for the first and second convolutional layers, respectively; 64 filters in both convolutional layers; 256 units in the dense layer; and the default learning rate of 0.001 for the Adam optimizer.

### 2.5 Feature importance analysis

Feature importance was estimated using a backpropagation-based Gradient×Input approach [37]. It measures the sensitivity of the model output with respect to each input feature. Unlike perturbation-based methods, such as SHAP (SHapley Additive exPlanations)[38], Grad×Input requires only a single backward pass, making it computationally efficient when working with high-dimensional genomic data.

The gradient of the model’s output with respect to each input feature was computed and multiplied by the corresponding input value. The absolute Grad×Input values were averaged across samples to obtain a global importance score for each feature.

Let denote the trained deep neural network, where represents the - dimensional input feature vector of a sample, and denotes the corresponding logit output before applying the sigmoid activation.

For a given sample, the local importance of each input feature i, x is computed using the Gradient×Input formulation as:

(6)

This formulation quantifies how sensitive the model output is to each input feature and how strongly that feature contributes to the case-control classification. To obtain a global importance score across N samples, the absolute Gradient×Input values are averaged over all samples:

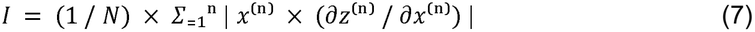

where x ⁽ⁿ⁾ is the value of feature i in sample n, z⁽ⁿ⁾ = f(x⁽ⁿ⁾) is the corresponding logit output. Finally, all feature importance scores are normalized as:

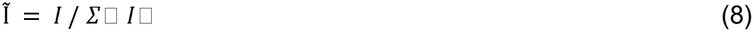

so that the total importance sums to 1.

The Gradient × Input approach was used to prioritize features based on the outputs of the deep neural network. In this way, significant gene-SNP pairs were identified as discriminative features contributing to the classification of case and control samples.

### 2.6 Functional and disease enrichment

Functional enrichment analysis was performed on the genes prioritized through the feature importance analysis to investigate their associated biological processes and pathways. Gene Ontology Biological Process (GO-BP) [39] and Reactome [40] pathway enrichment analyses were conducted in R using the *clusterProfiler* and *ReactomePA* packages, respectively. P-values were adjusted for multiple testing using the Benjamini-Hochberg method with an FDR threshold of <0.05 [41]. Disease-gene association analysis was further performed using the DisGeNET [42] database through the Enrichr platform.

### 2.7 Baseline methods

To demonstrate the effectiveness of the proposed MiSE-NET classifier, several baseline classification methods were independently applied to the integrated multi-omics dataset. The predictive performance of all classifiers was evaluated and compared.

#### Support vector machine (SVM)

SVM [43] is a supervised machine learning algorithm that separates samples from different classes by using hyperplanes. It is effective in high-dimensional feature spaces and small-sample datasets, such as gene expression data. Several studies in the literature employ SVM to classify samples based on gene expression levels and report promising performance results. Compared with other state-of-the-art machine learning algorithms, SVM often achieves superior classification results compared to many others [44]. In addition, some studies incorporate SVM within hybrid classification frameworks to further improve predictive performance [45,46].

In this study, an SVM with a linear kernel was used as a baseline classifier to compare the proposed non-linear model performance with a linear classifier. The *SVC* function from the scikit-learn library in Python was used with a linear kernel. All remaining parameters were set to their default values.

#### TabNet

TabNet [47], developed by Google researchers, is known as one of the state-of-the-art methods for tabular data. It includes an attention mechanism that enables feature selection within the network without any manual adjustment. The network dynamically learns the most discriminative features from the data and constructs the final model using the most significant ones. As a result, the model achieves high accuracy rates for classification, as validated in several studies for gene expression data.

Several studies in the literature have leveraged the power of TabNet to enhance model performance in genomic data analysis. In a study that performed classification of Alzheimer’s disease using gene expression data [48], the authors proposed a method called Differential Genes Screening TabNet (DGS-TabNet). In this approach, differential gene expression (DGE) analysis was conducted prior to TabNet to perform gene selection, thereby reducing the dimensionality of the input gene set and enhancing the performance of the conventional TabNet model. Compared with Neural Oblivious Decision Ensembles (NODE), MLP, and leading machine learning algorithms (e.g., SVM, Decision Tree, Random Forest), the proposed method achieved the highest classification performance. In another study applying state-of-the-art machine learning and deep learning algorithms to ten different cancer RNA-Seq datasets obtained from TCGA [49], the authors introduced the TabDEG method and reported an average accuracy of 93%, outperforming the competing approaches. Their proposed framework performs data augmentation prior to the conventional TabNet architecture to address the imbalance between the number of samples and features in the dataset.

The *TabNetClassifier* from the pytorch-tabnet library was used with default parameters.

#### Multilayer perceptron (MLP)

A multilayer perceptron (MLP) [50] is a simple artificial neural network consists of an input layer, one or more fully connected hidden layers, and an output layer. Each hidden layer applies an activation function to inputs to capture non-linear relations. Machine learning and deep learning studies commonly use the MLP classifier as a baseline for comparison with different algorithms [51,52]. In this study, we employed the *MLPClassifier* from the scikit-learn library as a baseline deep learning model, using the following hyperparameters: one hidden layer with 100 neurons, ReLU activation, Adam optimizer with learning rate of 0.001, and a maximum of 200 iterations.

## 3. Results

### 3.1 Benchmarking on the multi-omics data

The integrated omics dataset consisted of 582 samples (see Table 1) and 6,804 gene-SNP features generated from combinations of 63 genes and 108 SNPs. These features formed the input space for the proposed deep learning model to identify disease-associated genes and SNPs. The dataset was classified using baseline methods and the proposed MiSE-NET, and the performance results were compared. CAD diagnosed samples were labeled as 1, while the control samples were 0. The dataset was divided into training and test sets with an 80–20% split, and the test set was kept as an independent hold-out dataset. We saved the same train and test splits before training the models as numpy arrays. Z-score normalization was performed using the *StandardScaler* function in Python. Since the datasets with low sample size and high feature space require robust model evaluation, we performed a 5-fold cross-validation on the training set. *StratifiedKFold* method was applied to the dataset to preserve the same class distribution ratios between the folds. The benchmarking results of classifiers, mean ± standard deviation, are shown in Table 2.

**Table 2.** Cross-validation performance results (mean ± standard deviation).

| **Model** | **Accuracy** | **Precision** | **Recall** | **F1** | **ROC_AUC** | **MCC** |
|---|---|---|---|---|---|---|
| Linear SVM | 0.8301 ± 0.0326 | 0.9004 ± 0.0253 | 0.8593 ± 0.0455 | 0.8786 ± 0.0252 | 0.8805 ± 0.0346 | 0.5990 ± 0.0701 |
| MLP | 0.9011 ± 0.0257 | 0.9268 ± 0.0279 | 0.9372 ± 0.0244 | 0.9317 ± 0.0172 | 0.9360 ± 0.0333 | 0.7542 ± 0.0687 |
| TabNet | 0.8581 ± 0.0412 | 0.8942 ± 0.0255 | 0.9100 ± 0.0414 | 0.9018 ± 0.0294 | 0.8176 ± 0.0463 | 0.6471 ± 0.1008 |
| MiSE-NET (Proposed model) | **0.9355 ± 0.0076** | **0.9398 ± 0.0200** | **0.9731 ± 0.0124** | **0.9559 ± 0.0048** | **0.9635 ± 0.0198** | **0.8389 ± 0.0192** |

After 5-fold cross-validation, the obtained confusion matrices were row-normalized and then averaged for each classifier (Fig 3).

**Fig 3.**
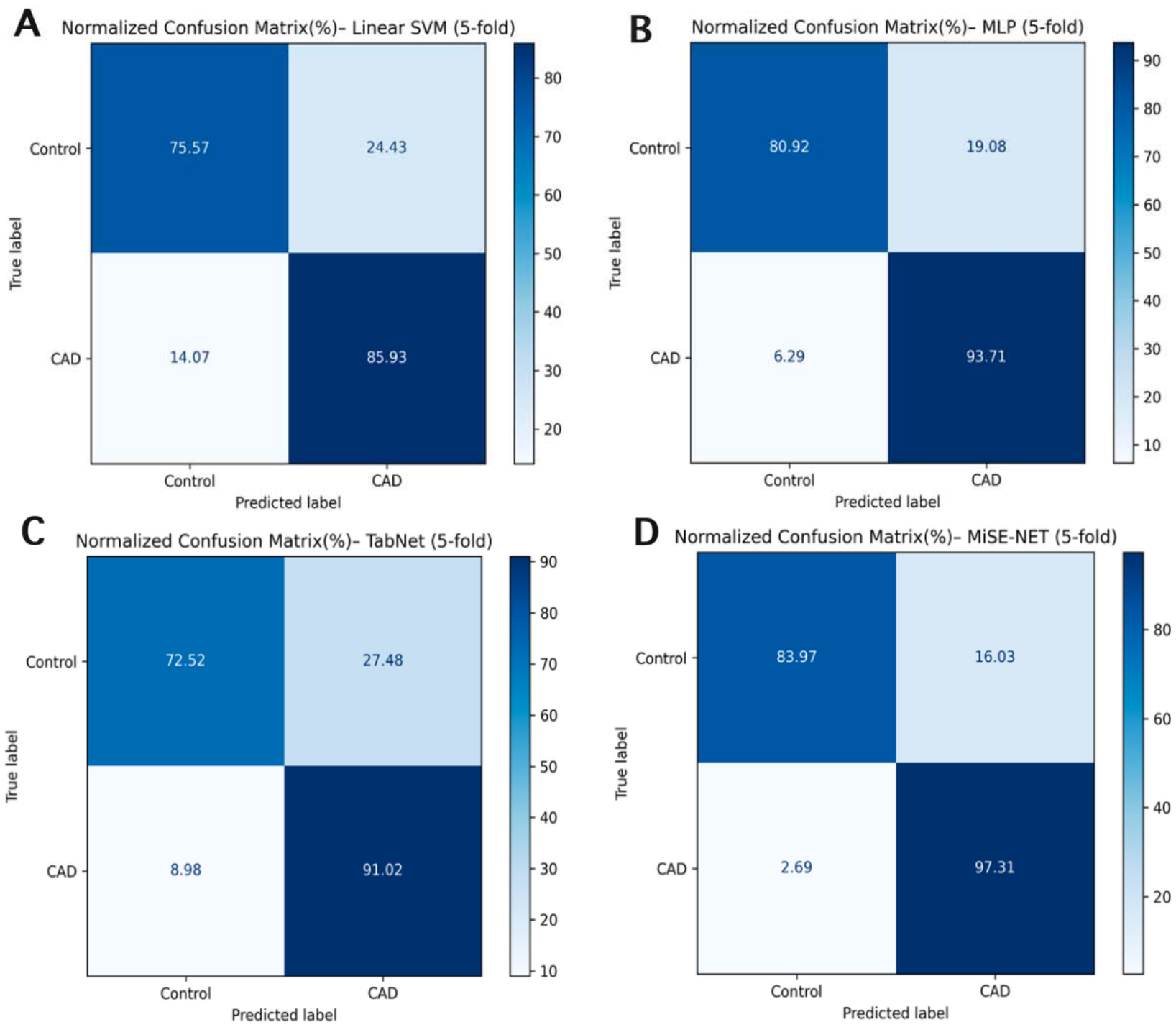
Normalized confusion matrices for each classifier after 5-fold cross validation. (A) Linear SVM (B) MLP (C) TabNet (D) MiSE-NET.

The proposed MiSE-NET model achieved the highest performance across all baseline methods on all evaluation metrics. While MLP shows competitive results among baseline models, yet MiSE-NET provides higher performance results with lower variance across folds. These findings demonstrate the effectiveness of the proposed architecture in capturing disease-relevant patterns from the paired gene–SNP features.

### 3.2 Independent test set results

Independent test set results were provided to evaluate generalization performance on the hold-out test data. Comparative classification metrics are summarized in Table 3, and the corresponding confusion matrices for each classifier are given in **Supp Figure 1**.

**Table 3.** Independent test set classification results.

| **Model** | **Accuracy** | **Precision** | **Recall** | **F1** | **ROC_AUC** | **MCC** |
|---|---|---|---|---|---|---|
| Linear SVM | 0.9487 | 1.0000 | 0.9286 | 0.9630 | 0.9903 | 0.8864 |
| MLP | 0.9573 | 1.0000 | 0.9405 | 0.9693 | 0.9989 | 0.9037 |
| TabNet | 0.9316 | 0.9524 | 0.9524 | 0.9524 | 0.9156 | 0.8312 |
| MiSE-Net (Proposed model) | **0.9829** | 1.0000 | **0.9762** | **0.9880** | **0.9993** | **0.9594** |

Table 3 shows that the proposed model, MiSE-NET, outperformed the baseline models with an accuracy score of 98% for the independent test set. These results confirm that MiSE-NET generalizes well to unseen data and outperforms the baseline models.

### 3.3 Ablation study

An ablation study was conducted to demonstrate the contributions of the squeeze-and-excitation attention blocks and the mixture-of-experts routing mechanisms within the MiSE-NET model. To this end, two additional models were employed to evaluate classification performance. One of these models only contained CNN blocks, while the other one integrated SE attention blocks in addition to CNN layers. Comparative performance metrics of all models are provided in Fig. 4.

**Fig 4.**
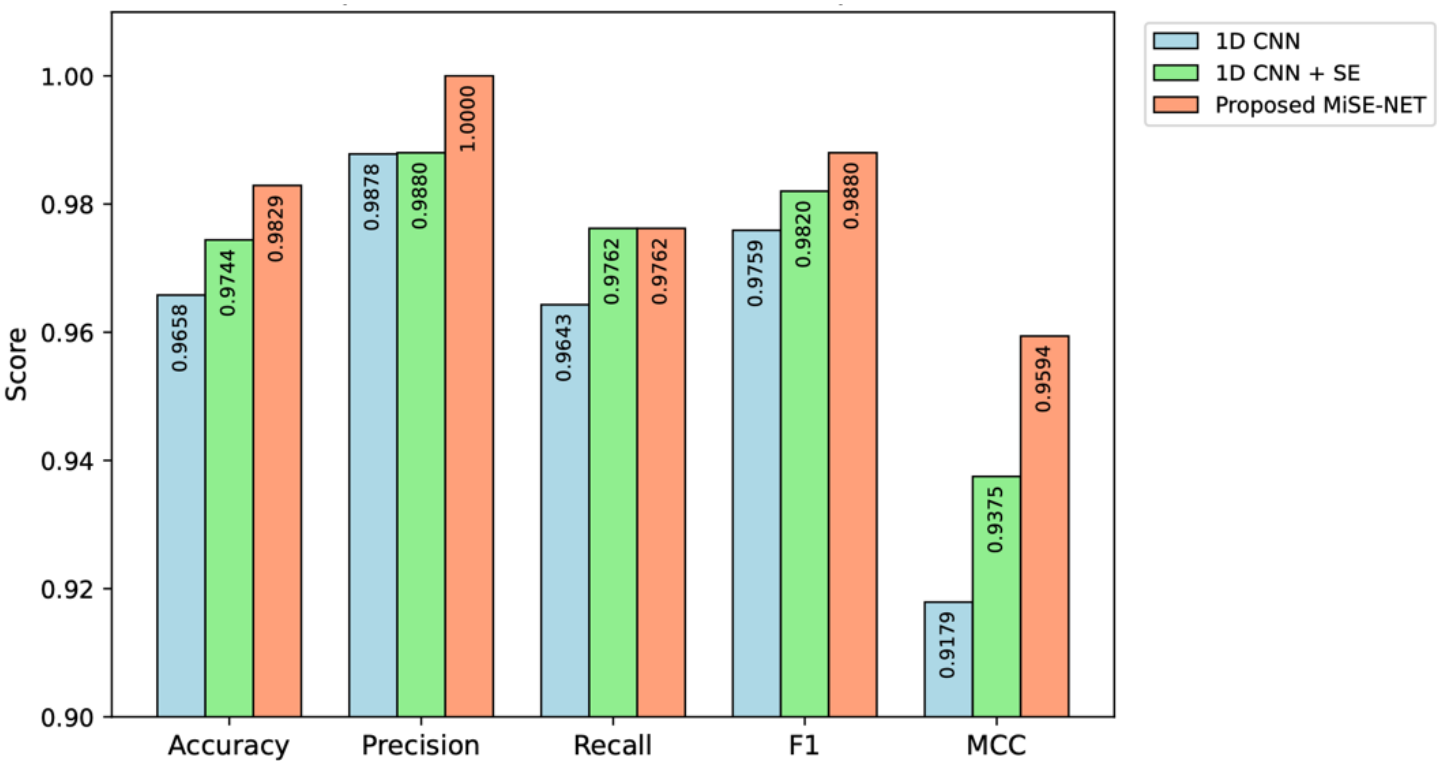
Independent test performance comparison of the MiSE-NET components in the ablation study.

As shown in Fig. 4, adding SE and MoE components improved classification performance across all evaluation metrics. While the base 1D CNN produced good results, integrating SE blocks led to significant improvements. The MiSE-NET architecture with the MoE routing mechanism achieved the best performance results.

### 3.4 Feature importance

The importance scores of the most discriminant features were obtained by Gradient*Input method. For each fold of the 5-fold cross-validation, the top 200 features with the highest importance scores were identified. Features that appeared among the top 200 in at least three, out of five folds were considered significant, resulting in 55 gene-SNP features. These 55 features consist of 20 unique genes and 47 unique SNPs. A gene-SNP network is visualized using CytoScape [53] tool, and shown in Fig 5. Importance scores of the prioritized features are shown in Supp Table 1.

**Fig 5.**
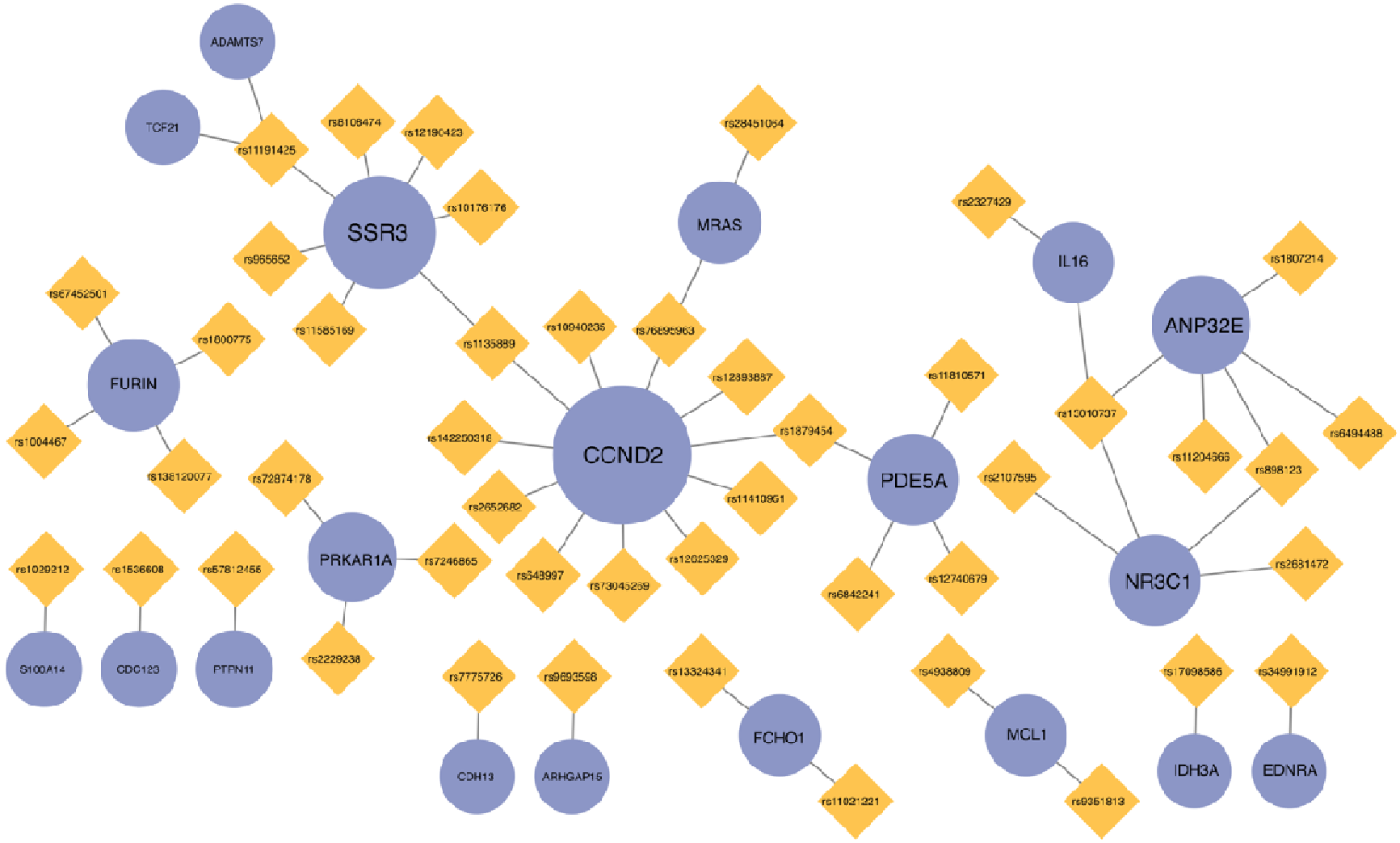
Gene-SNP network resulted from feature importance analysis. Circle and diamond shape show genes and SNPs, respectively. Genes have sizes based on their importance scores and relations with SNPs.

As shown in the network, CCND2 had the highest number of SNP connections and was one of the prominent genes identified by MiSE-NET. CCND2_rs12893887 was the top-ranked feature. The rs12893887 variant has previously been associated with coronary artery disease in a large-scale genome-wide association study [54]. No direct regulatory relationship between rs12893887 and CCND2 has been reported. This gene-SNP pair may represent a previously unreported association identified by MiSE-NET, subject to further investigation.

PTPN11_rs57812455 was the second-ranked feature. PTPN11 and rs57812455 have both been individually reported in CAD-related studies, but no direct regulatory relationship between this SNP and PTPN11 has been established [55,56]. This gene-SNP pair may also represent an unexplored relationship in CAD.

SSR3_rs10176176 was the third-ranked feature, making SSR3 another prominent gene in the network. PDE5A and ANP32E were also among the remarkable genes identified by MiSE-NET. Previous studies have provided evidence for the role of PDE5A in CAD, with genetic evidence reported at the chromosome 4q27 CAD locus [57]. Evidence directly linking SSR3 and ANP32E to CAD is more limited. The high ranking of SSR3_rs10176176 makes this gene-SNP pair as a candidate for further investigation.

The model outcomes support the ability of MiSE-NET to identify both previously reported CAD-associated signals and less explored gene-SNP relationships. These findings provide a set of candidates for further biological and functional investigation.

### 3.5 Functional enrichment analysis

To identify biological pathways associated with the 20 prioritized unique genes derived from 55 important features (i.e. gene-SNP pairs), enrichment analyses were performed. GO-BP and Reactome enrichment analyses were performed to examine biological processes and pathways, while DisGeNET enrichment analysis was performed to identify disease associations (Fig 6). The Benjamini-Hochberg method was used for p-value adjustment.

**Fig 6.**
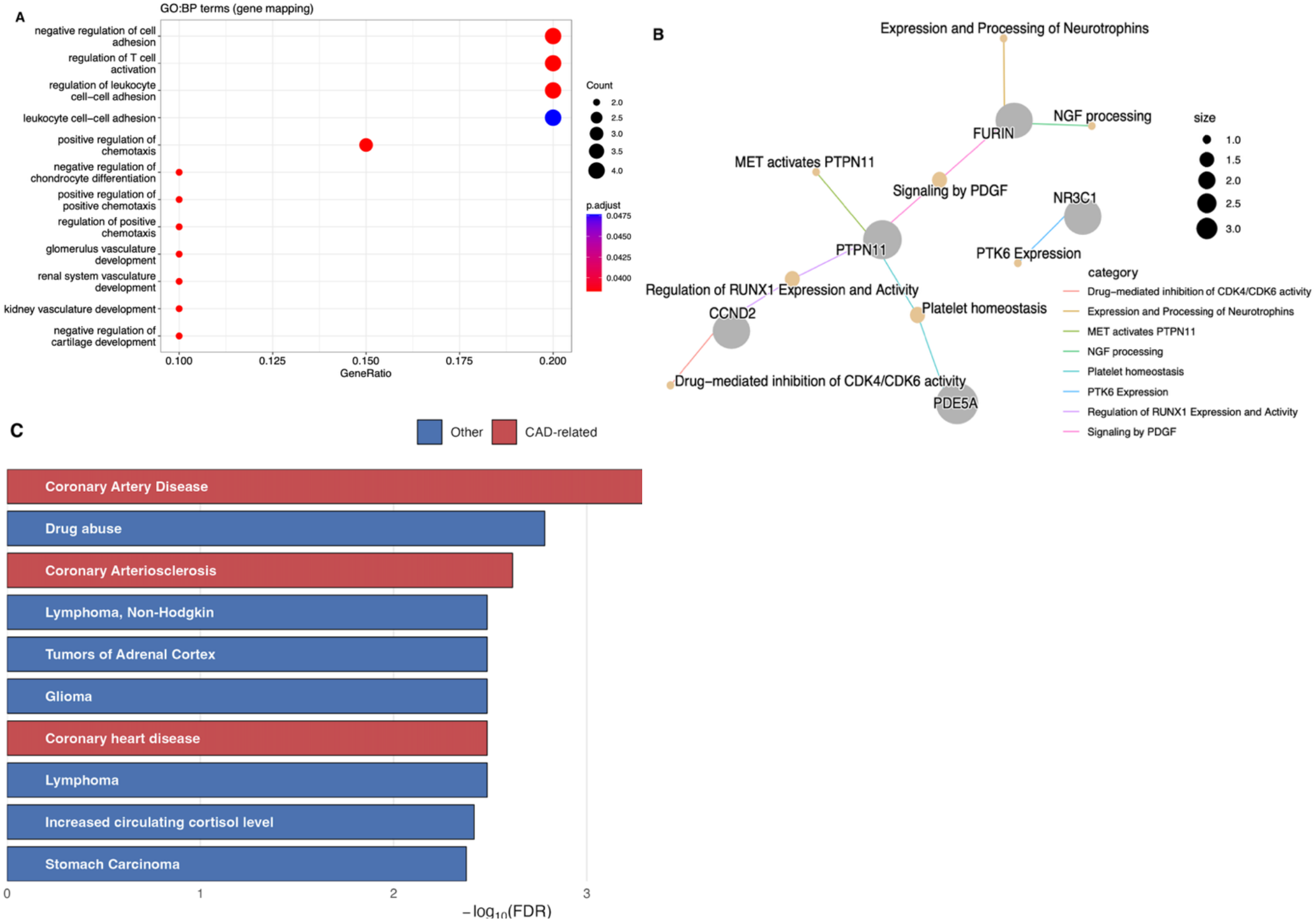
Enrichment analysis using GO and Reactome, and disease association analysis using DisGeNET. **(A)** Dot plot representing GO-BP enrichment results. **(B)** Cnet plot based on Reactome pathway enrichment analysis. **(C)** Gene–disease association analysis using DisGeNET.

GO biological process enrichment analysis revealed an overrepresentation of cell adhesion-related pathways, including regulation of T cell activation and leukocyte cell-cell adhesion (Fig 6A). These processes play a key role in endothelial-immune interactions that contribute to CAD progression. The enrichment of chemotaxis-related terms further supports the role of immune cell migration to the vessel wall, a critical process in the early stages of CAD development. Overall, the functional profile suggests that the prioritized genes are closely connected to inflammatory and vascular mechanisms underlying CAD pathogenesis.

The Reactome cnetplot illustrates the functional interactions between the prioritized genes and significantly enriched pathways (Fig 6B). In this network, larger pathway nodes represent terms containing a greater number of mapped genes, while gene nodes are connected to the pathways in which they participate. PTPN11 and FURIN are linking multiple signaling-related pathways, including Signaling by PDGF, MET activates PTPN11, and Expression and Processing of Neurotrophins. CCND2 is associated with drug-mediated inhibition of CDK4/CDK6 activity, whereas PDE5A is linked to platelet homeostasis, highlighting pathways relevant to vascular regulation. The convergence of genes within platelet, growth factor, and neurotrophin-related signaling pathways suggests coordinated involvement in proliferative and vascular processes implicated in CAD pathophysiology.

Disease enrichment analysis using the DisGeNET database revealed the coronary artery disease-related conditions (Fig 6C). Ten out of the 20 genes overlapped with the 981 CAD-associated genes reported in the DisGeNET database. Also, *Coronary Arteriosclerosis* and *Coronary heart disease* ranked among the top 10 most significant terms, with *Coronary Artery Disease* showing the highest statistical significance.

### 3.6 Gene Expression-Based Comparison of MiSE-NET and S-PrediXcan Outputs

Since our framework is based on using summary-level GWAS data, to benchmark the outcomes of the proposed model against the established integration tools, we employed S-PrediXcan. It uses Elastic Net regression to predict gene expression from the cis-SNPs and estimates the gene-trait association.

Unlike PrediXcan, which requires individual-level genotype data, S-PrediXcan operates directly on GWAS summary statistics. S-PrediXcan requires information such as rsID, effect allele, non-effect allele, effect size (beta), standard error, and p-value. The GWAS Catalog summary statistics were not used while performing S-PrediXcan because they did not contain all the required features. Therefore, CARDIoGRAMplusC4D summary statistics, which provide the complete required information, were used for downstream S-PrediXcan analyses.

S-PrediXcan analyses were performed across five cardiovascular-relevant tissues: Artery Aorta, Artery Coronary, Artery Tibial, Heart Atrial Appendage, and Heart Left Ventricle, same as in our framework. Tissue-specific covariance files were downloaded from the PredictDB (http://predictdb.org/). For each tissue type, gene-level association statistics were obtained. To derive a consensus gene set across five tissues, we integrated tissue-specific p-values using Fisher’s combined probability test and ranked genes based on their combined p-values. The top 20 ranked genes were selected for comparison with the MiSE-NET-produced gene set based on their expression profiles in the independent test set.

Violin boxplots were generated to compare the expression profiles of the two groups for genes identified by MiSE-NET and S-PrediXcan on the hold-out test data separately. The Mann-Whitney U test was applied to assess group differences between case and control samples. The resulting p-values were adjusted using the Benjamini-Hochberg false discovery rate (FDR) method.

Genes derived from MiSE-NET show remarkable expression differences between CAD and control samples. Particularly, CCND2, SSR3, PRKAR1A, FURIN, PDE5A, NR3C1, EDNRA, ARHGAP15, and PTPN11 exhibit important changes in median expression. The majority of MiSE-NET derived genes display significant case-control divergence. On the other hand, a substantial proportion of S-PrediXcan derived genes do not demonstrate significant expression differences between groups. Although a subset of genes (including RPL13, FHL3, DHX58, THOC5, TRIP4, and ATF6B) reaches statistical significance, the distributions frequently overlap between CAD and control samples. When the top 20 genes from these approaches were considered, there was only one overlapping gene, MRAS.

These results demonstrate that MiSE-NET-prioritized genes show stronger case-control expression discrimination than those identified by S-PrediXcan. Since genes with strong discriminatory power are more likely to be associated with CAD, MiSE-NET derived genes appear to better capture disease-relevant molecular signals.

### 3.7 Performance of MiSE-NET with different tissue type

In genomic studies of coronary heart disease, blood is the second most commonly analyzed tissue type after heart tissue. To validate the outcomes of the proposed MiSE-NET, we applied the same pipeline to blood tissue and compared the classification performance with baseline methods.

As GWAS summary statistics contains disease-related information, we kept the same GWAS dataset used for heart tissue. On the eQTL side, the GTEx and STARNET databases were filtered for blood tissue. To increase the number of eQTLs, the study by Lepik et al. [58], obtained from the eQTL Catalogue [59], was also included in the analysis. For transcriptomic data, the GEO database was queried using the terms “homo sapiens” and “coronary artery disease” for blood tissue. A total of four microarray datasets were obtained from the GEO database. Detailed information for these datasets is provided in the Table 4.

**Table 4.** Microarray datasets of blood tissue.

| **GEO ID** | **Case** | **Control** | **Total** | **Tissue** | **GPL** |
|---|---|---|---|---|---|
| GSE12288 [60] | 110 | 112 | 222 | blood cells | GPL96 |
| GSE66360 [61] | 49 | 50 | 99 | arterial blood | GPL570 |
| GSE71226 | 3 | 3 | 6 | peripheral blood | GPL570 |
| GSE7638 [62] | 110 | 50 | 160 | peripheral blood | GPL571 |
|  | **272** | **215** | **487** |  |  |

The microarray datasets were merged based on common gene names and batch effects were corrected using the *removeBatchEffect* function from the limma package in R. The final gene expression dataset consisted of 487 samples and 12,494 genes. The same feature representation procedure used for heart tissue was applied to blood eQTL data to prepare the dataset for training the deep neural network. In the final dataset, a total of 12,025 features were generated through the p-value-weighted cartesian product of 185 SNPs and 65 genes.

The dataset was split into training and testing sets using an 80–20% ratio. The same models used for comparison in heart tissue were also applied to the blood tissue, and comparative performance results were obtained. The classification performance of the models is presented in Figure 8. MiSE-NET achieved the highest performance across all the metrics. The relatively lower classification performance compared to heart tissue suggests that blood is a more challenging but still relevant tissue type for CAD. Overall, the results show that the proposed model generalizes well to a different tissue type and outperforms other state-of-the-art methods.

## 4. Discussion and conclusion

Coronary artery disease is one of the most common diseases worldwide, with a high mortality rate [63]. Understanding the underlying mechanisms of the disease at the genomic level is important for identifying disease-related factors. Identification of these factors may contribute to early detection and prevention of the disease.

To investigate the disease more comprehensively, multi-omics approaches that consider different data sources such as genomics, transcriptomics, proteomics, etc., have become important. In this study, we developed a deep neural network pipeline with an attention mechanism, called MiSE-NET, for CAD classification and the identification of disease-associated features. The model uses both genomic and transcriptomic data and produces a novel feature space for neural network training. The high classification performance of the model supports its ability to distinguish diseased and healthy samples and identify the important features.

One of the novel contributions of the proposed model is the generation of weighted gene-SNP features rather than using solely gene expression values. Before model training, eQTL p-values were transformed into weights and used to scale the corresponding gene expression values, to pair up genes with the disease-associated SNPs. In this way, the model gives more importance to expression features supported by disease-related genetic signals. The weighted gene-SNP features were then used to train MiSE-NET for CAD classification and identification of important features.

MiSE-NET achieved 98.29% accuracy on the independent, held-out test set and performed better than the baseline models such as SVM, MLP, and TabNet. An ablation study was conducted to demonstrate the contributions of the squeeze-and-excitation attention blocks and the mixture-of-experts routing mechanisms within the MiSE-NET model. Performance increased from 1D CNN to 1D CNN+SE and then reached its best level with MiSE-NET.

Another important goal of MiSE-NET was to identify gene-SNP features that contribute to CAD disease vs control samples discrimination. The Gradient*Input method was used for feature importance analysis and identified a set of 55 gene-SNP features with 20 unique genes and 47 unique SNPs. Several of these genes and SNPs have previously been linked to CAD or related cardiovascular processes, while others have limited evidence of an association with CAD. The feature importance analysis of MiSE-NET highlights potentially unexplored regulatory relationships between CAD-associated genes and SNPs by prioritizing gene-SNP pairs instead of only genes.

The top five highlighted feature pairs were CCND2_rs12893887, PTPN11_rs57812455, SSR3_rs10176176, PRKAR1A_rs72874178, and MRAS_rs28451064. CCND2, PTPN11, and MRAS have been associated with CAD or related cardiovascular processes such as atherosclerosis [55,64,65]. On the other hand, the prioritization of SSR3 and PRKAR1A presents them as potential novel candidate genes for CAD. Another novel contribution of MiSE-NET was the identification of unexplored gene-SNP relationships. Among the top five features, the SNPs rs12893887, rs57812455, rs10176176, and rs28451064 have previously been associated with CAD or myocardial infarction [66,67]. However, their relationships with the corresponding genes identified by MiSE-NET (CCND2, PTPN11, SSR3, and MRAS) have not been established yet (Figure 5). These gene-SNP pairs demonstrate potential novel candidate relationships for CAD.

Other genes with the highest numbers of CAD-associated SNP connections among the 20 unique genes prioritized by MiSE-NET were PDE5A and ANP32E. PDE5A, known as phosphodiesterase 5A, is responsible for the regulation of vascular smooth muscle relaxation. Its relationship with CAD has been examined in the literature previously [57,68]. ANP32E was another gene identified by MiSE-NET. Its relationship with CAD has not been validated in the literature, making it another novel candidate gene for the disease.

To evaluate the performance of MiSE-NET against state-of-the-art methods in another tissue related to CAD, whole blood expression profiles were analysed using the same pipeline. The same GWAS data and the blood tissue-specific eQTLs were used to prepare the feature space. The performance of MiSE-NET demonstrates its capability in other tissue types. Compared to the heart tissue results, whole blood expression analysis demonstrated lower performances for all methods indicating that whole blood can be considered a secondary tissue type for CAD studies.

To compare the power of MiSE-NET with other disease-gene association methods, S-PrediXcan, a widely used transcriptome-wide association method, was selected. CAD-associated gene lists from each method were obtained, and expression changes between case and control samples for these genes were explored (Figure 7). Genes that were prioritized by MiSE-NET, such as CCND2, SSR3, FURIN, PDE5A, and PTPN11, showed prominent expression differences between the two sample groups. S-PrediXcan-derived genes showed mostly overlapping expression levels. Besides the expression-level comparison, there is another crucial difference between these two approaches in terms of the required data sources. While MiSE-NET only needs SNP association p-values from GWAS data, S-PrediXcan requires detailed information such as the effect allele, non-effect allele, effect size, etc. MiSE-NET can use less GWAS data to achieve higher performance.

**Fig 7.**
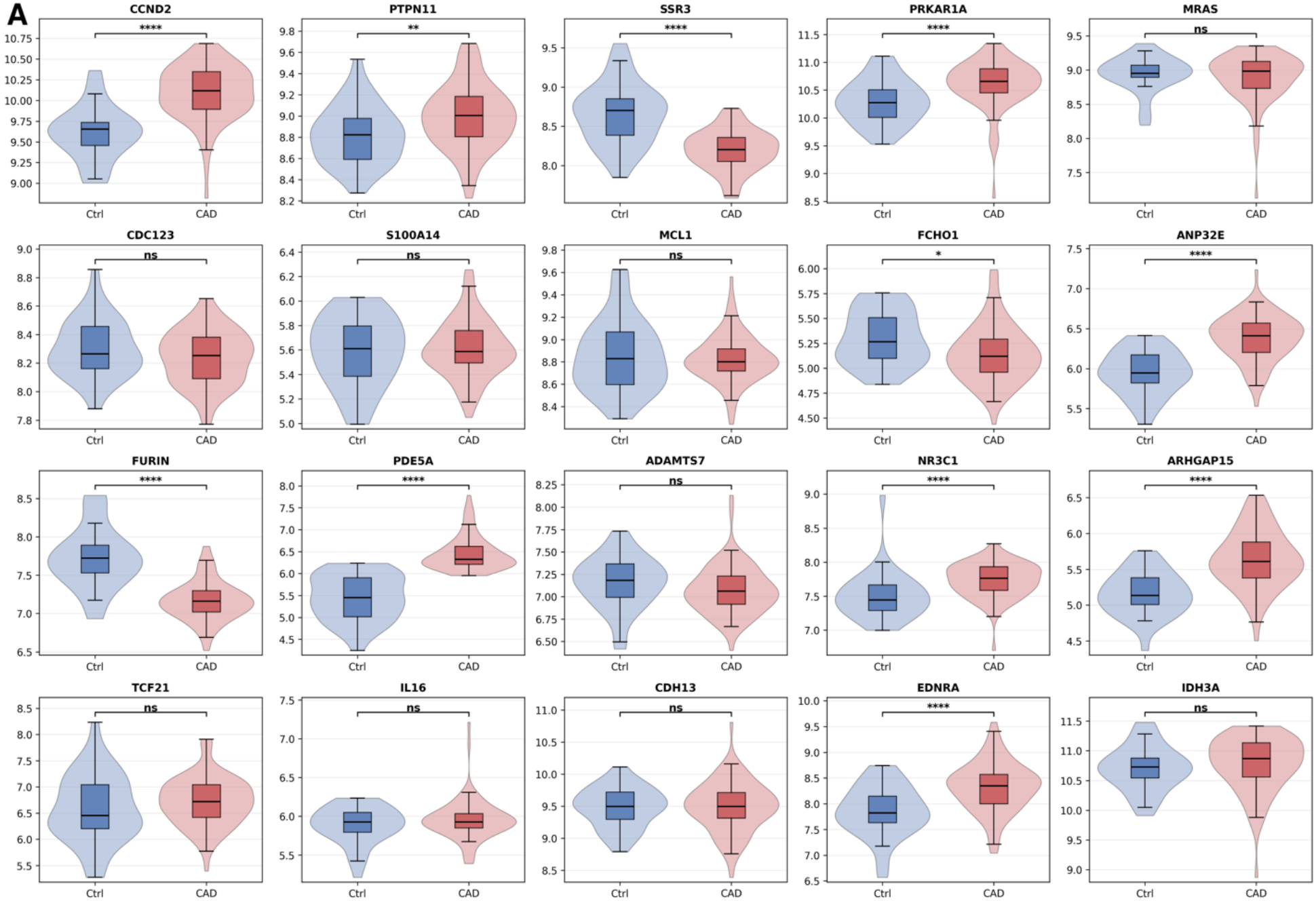
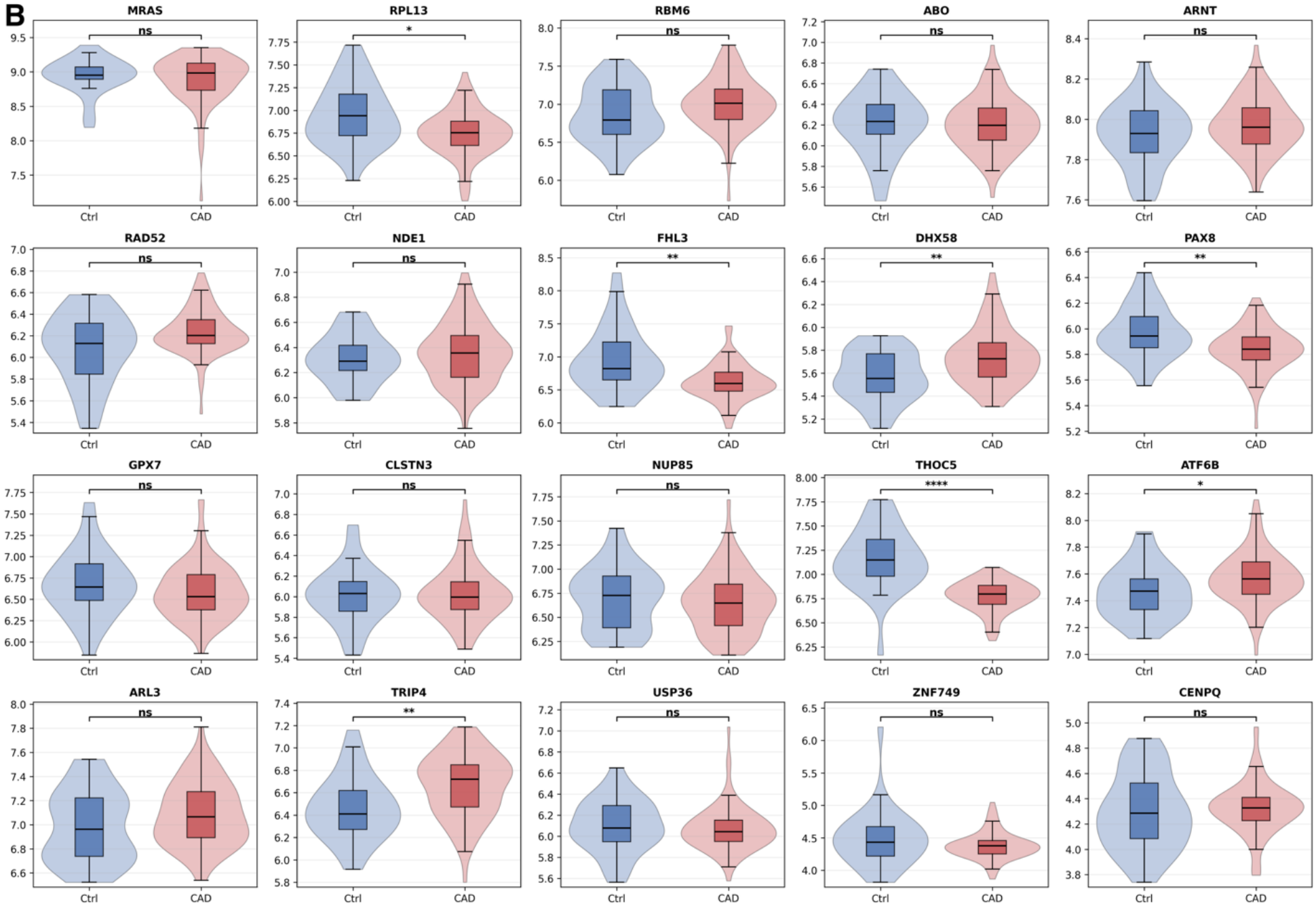
Differential gene expression between CAD and control samples for MiSE-NET (A) and S-PrediXcan (B). Violin boxplots show the distribution of gene expression levels in control (Ctrl) and coronary artery disease (CAD) samples, indicating the median. The significance is denoted using FDR-adjusted q-values as follows: *\*q < 0.05; **q < 0.01; ***q < 0.001; ***q < 0.0001; ns, not significant.* Exact p-values and q-values for S-PrediXcan and MiSE-NET are provided in Supplementary Tables 2 and 3, respectively.

**Fig 8.**
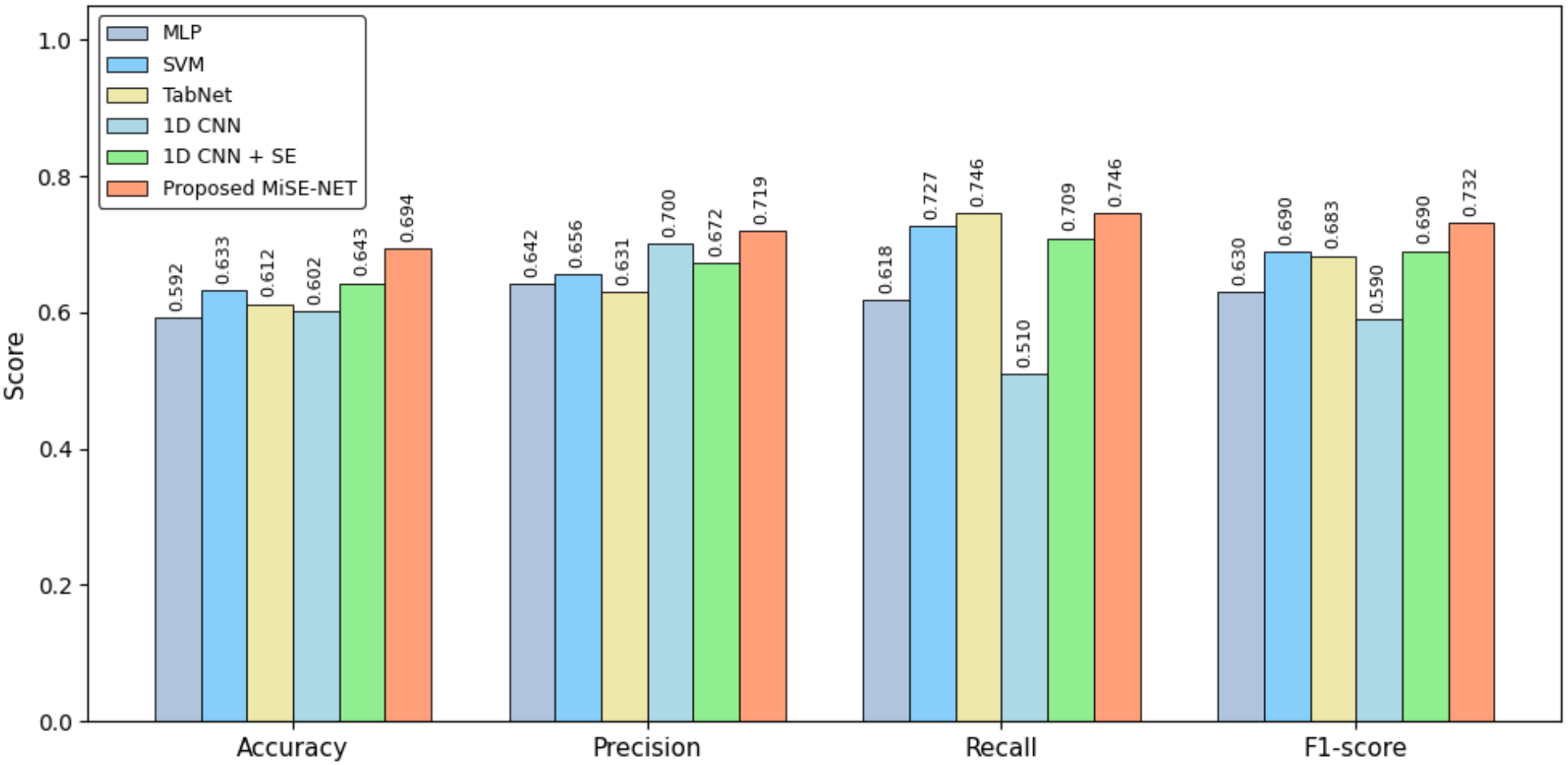
Comparison of classification performance on blood tissue.

In conclusion, MiSE-NET can be considered as a multi-omics integration and classification tool for genomic and transcriptomic datasets, while also enabling model interpretability through the identification of important gene-SNP features. Future studies can adapt MiSE-NET to other tissues or diseases. Specifically, the scope of this study can be extended to cardiometabolic disorders such as type 2 diabetes (T2D) and obesity because of their close interaction with CAD. In relation to these diseases, liver and adipose tissues can be examined as additional tissue types.

## Data Availability

All data produced are available online at:
GWAS summary statistics were obtained from the GWAS Catalog (https://www.ebi.ac.uk/gwas/docs/downloads/summary-statistics) and the CARDIoGRAMplusC4D consortium (https://cardiogramplusc4d.org).
The eQTL summary statistics were obtained from two widely used resources, GTEx (https://www.gtexportal.org/home/downloads/adult-gtex/qtl) and STARNET (http://starnet.mssm.edu). 
Transcriptomic datasets were retrieved from the Gene Expression Omnibus (GEO) (https://www.ncbi.nlm.nih.gov/geo/) repository with GEO access IDs: GSE26887, GSE42955, GSE57338, GSE5406, GSE67492

https://cardiogramplusc4d.org

https://www.gtexportal.org/home/downloads/adult-gtex/qtl)

http://starnet.mssm.edu

https://www.ncbi.nlm.nih.gov/geo/

