## Supplementary materials for "A Novel Attention-Based Mixture-of-Experts Framework for Multi-Omics Data Integration"

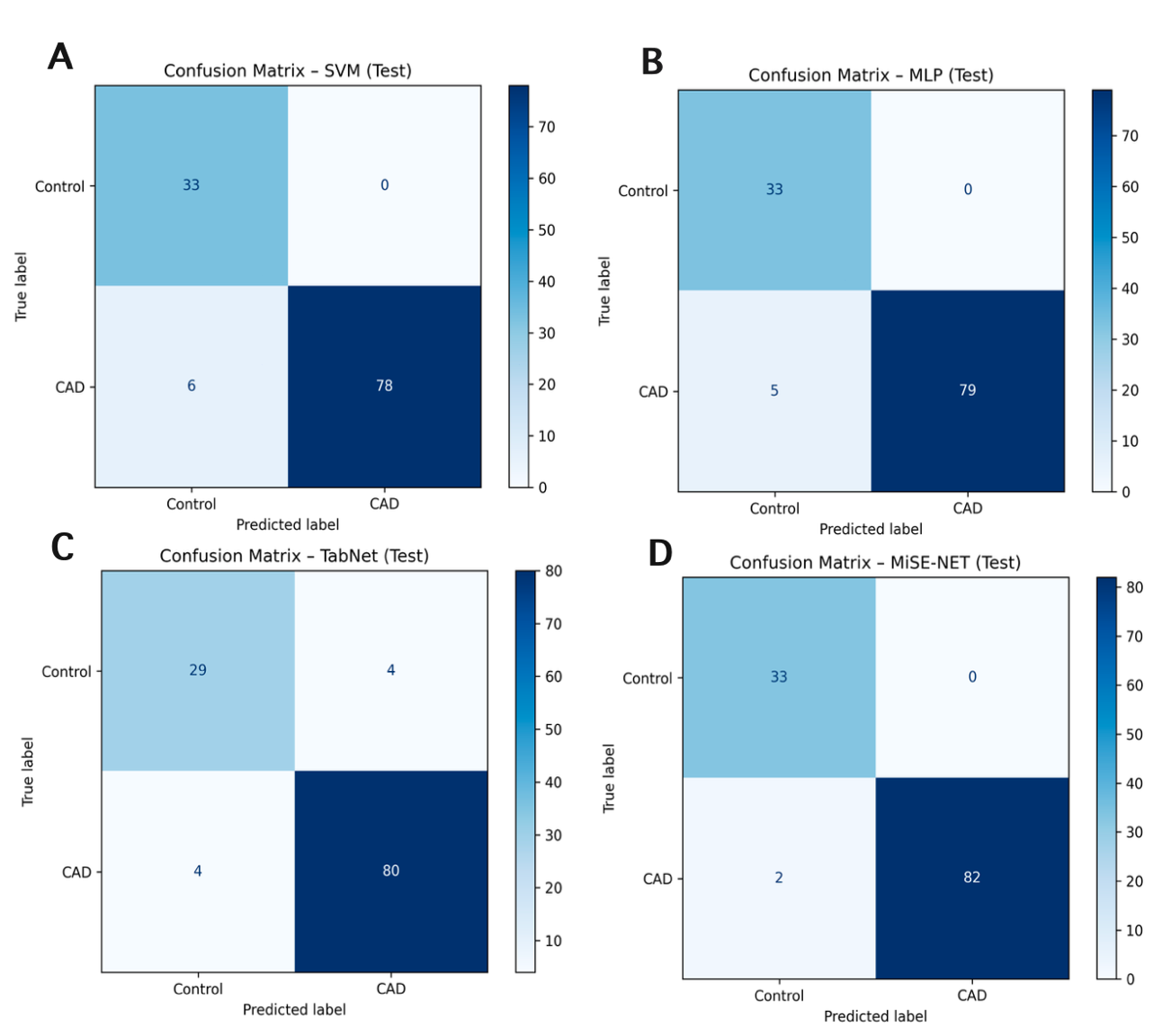

**Supplementary Figure 1. Confusion matrices for each classifier after independent test set evaluation.** **(A) Linear SVM (B) MLP (C) TabNet (D) MiSE-NET**

**Supplementary Table 1. Top features commonly observed in at least three folds out of five folds.**

| **rank** | **feature** | **gene** | **snp** | **mean_importance** |
| --- | --- | --- | --- | --- |
| **1** | **CCND2_rs12893887** | CCND2 | rs12893887 | 0.00047089647051590277 |
| **2** | **PTPN11_rs57812455** | PTPN11 | rs57812455 | 0.0004187346985498692 |
| **3** | **SSR3_rs10176176** | SSR3 | rs10176176 | 0.00041804453934316785 |
| **4** | **PRKAR1A_rs72874178** | PRKAR1A | rs72874178 | 0.000399642630767005 |
| **5** | **MRAS_rs28451064** | MRAS | rs28451064 | 0.0003956106006462329 |
| **6** | **CCND2_rs142250318** | CCND2 | rs142250318 | 0.00038805946524835493 |
| **7** | **PRKAR1A_rs7246865** | PRKAR1A | rs7246865 | 0.00037477027194559 |
| **8** | **CDC123_rs1536608** | CDC123 | rs1536608 | 0.00036552496252672693 |
| **9** | **CCND2_rs1879454** | CCND2 | rs1879454 | 0.00035027627478807565 |
| **10** | **S100A14_rs1029212** | S100A14 | rs1029212 | 0.00034443247564388223 |
| **11** | **CCND2_rs11410951** | CCND2 | rs11410951 | 0.0003441544316882325 |
| **12** | **SSR3_rs8108474** | SSR3 | rs8108474 | 0.0003423881662874821 |
| **13** | **MCL1_rs9351813** | MCL1 | rs9351813 | 0.0003410197524687617 |
| **14** | **FCHO1_rs11021221** | FCHO1 | rs11021221 | 0.0003371214754287495 |
| **15** | **ANP32E_rs13010737** | ANP32E | rs13010737 | 0.0003279485809869247 |
| **16** | **CCND2_rs648997** | CCND2 | rs648997 | 0.0003268263703667681 |
| **17** | **FURIN_rs1004467** | FURIN | rs1004467 | 0.000326300938060586 |
| **18** | **FURIN_rs138120077** | FURIN | rs138120077 | 0.0003189470189724832 |
| **19** | **SSR3_rs965652** | SSR3 | rs965652 | 0.00031704542202480774 |
| **20** | **CCND2_rs76895963** | CCND2 | rs76895963 | 0.00030674215053822423 |
| **21** | **PDE5A_rs6842241** | PDE5A | rs6842241 | 0.000305884459578594 |
| **22** | **ANP32E_rs11204666** | ANP32E | rs11204666 | 0.000305516977811506 |
| **23** | **SSR3_rs11191425** | SSR3 | rs11191425 | 0.0003042326282975629 |
| **24** | **ADAMTS7_rs11191425** | ADAMTS7 | rs11191425 | 0.000303884295580251 |
| **25** | **NR3C1_rs2681472** | NR3C1 | rs2681472 | 0.00030379501972841024 |
| **26** | **CCND2_rs73045269** | CCND2 | rs73045269 | 0.00030165128682216894 |
| **27** | **ANP32E_rs6494488** | ANP32E | rs6494488 | 0.000301380333940481 |
| **28** | **ANP32E_rs1807214** | ANP32E | rs1807214 | 0.0003000770961340483 |
| **29** | **NR3C1_rs898123** | NR3C1 | rs898123 | 0.0002987265950348121 |
| **30** | **FURIN_rs1800775** | FURIN | rs1800775 | 0.00029456123123377425 |
| **31** | **SSR3_rs12190423** | SSR3 | rs12190423 | 0.0002941878831298413 |
| **32** | **MCL1_rs4938809** | MCL1 | rs4938809 | 0.00029404585149566455 |
| **33** | **CCND2_rs10940235** | CCND2 | rs10940235 | 0.0002931604671340092 |
| **34** | **ARHGAP15_rs9693598** | ARHGAP15 | rs9693598 | 0.000293031365344085 |
| **35** | **TCF21_rs11191425** | TCF21 | rs11191425 | 0.0002927283690432221 |
| **36** | **IL16_rs13010737** | IL16 | rs13010737 | 0.0002921709243999605 |
| **37** | **PDE5A_rs11810571** | PDE5A | rs11810571 | 0.0002919003684204328 |
| **38** | **FCHO1_rs13324341** | FCHO1 | rs13324341 | 0.00029176888749985125 |
| **39** | **IL16_rs2327429** | IL16 | rs2327429 | 0.0002887388406430625 |
| **40** | **PDE5A_rs1879454** | PDE5A | rs1879454 | 0.0002882973050491009 |
| **41** | **CCND2_rs12625329** | CCND2 | rs12625329 | 0.00028731959627569133 |
| **42** | **MRAS_rs76895963** | MRAS | rs76895963 | 0.00028543881548508164 |
| **43** | **CCND2_rs2652682** | CCND2 | rs2652682 | 0.00028394544099049186 |
| **44** | **PDE5A_rs12740679** | PDE5A | rs12740679 | 0.0002824301217896284 |
| **45** | **CDH13_rs7775726** | CDH13 | rs7775726 | 0.00028040778285376346 |
| **46** | **SSR3_rs1135889** | SSR3 | rs1135889 | 0.00027792995875417826 |
| **47** | **SSR3_rs11585169** | SSR3 | rs11585169 | 0.00027338241212065083 |
| **48** | **NR3C1_rs13010737** | NR3C1 | rs13010737 | 0.00026631968984382475 |
| **49** | **ANP32E_rs898123** | ANP32E | rs898123 | 0.00026504103047086583 |
| **50** | **EDNRA_rs34991912** | EDNRA | rs34991912 | 0.0002647919708277745 |
| **51** | **FURIN_rs67452501** | FURIN | rs67452501 | 0.00026472313949471224 |
| **52** | **CCND2_rs1135889** | CCND2 | rs1135889 | 0.00025932294104289246 |
| **53** | **PRKAR1A_rs2229238** | PRKAR1A | rs2229238 | 0.0002576220833128503 |
| **54** | **IDH3A_rs17098586** | IDH3A | rs17098586 | 0.000255049451607667 |
| **55** | **NR3C1_rs2107595** | NR3C1 | rs2107595 | 0.0002457698091543158 |

**Supplementary Table 2. Exact p-values and Benjamini–Hochberg adjusted q-values for differential expression analysis between case and control samples for proposed MiSE-NET.**

| **gene name** | **p-value** | **q-value** |
| --- | --- | --- |
| CCND2 | 4.329157e-10 | 2.886104e-09 |
| PTPN11 | 4.458859e-03 | 8.917718e-03 |
| SSR3 | 1.312460e-08 | 5.249842e-08 |
| PRKAR1A | 3.383739e-05 | 7.519419e-05 |
| MRAS | 7.921832e-01 | 9.319802e-01 |
| CDC123 | 1.856881e-01 | 2.652687e-01 |
| S100A14 | 9.011829e-01 | 9.941773e-01 |
| MCL1 | 9.444684e-01 | 9.941773e-01 |
| FCHO1 | 7.225873e-03 | 1.313795e-02 |
| ANP32E | 1.215879e-09 | 6.079397e-09 |
| FURIN | 1.136287e-10 | 1.136287e-09 |
| PDE5A | 1.536549e-15 | 3.073098e-14 |
| ADAMTS7 | 4.662360e-02 | 7.770600e-02 |
| NR3C1 | 7.081693e-06 | 2.023341e-05 |
| ARHGAP15 | 2.224338e-08 | 7.414460e-08 |
| TCF21 | 2.154776e-01 | 2.873034e-01 |
| IL16 | 4.222383e-01 | 5.277979e-01 |
| CDH13 | 9.975836e-01 | 9.975836e-01 |
| EDNRA | 1.080693e-05 | 2.701733e-05 |
| IDH3A | 1.758240e-01 | 2.652687e-01 |

**Supplementary Table 3. Exact p-values and Benjamini–Hochberg adjusted q-values for differential expression analysis between case and control samples for SPrediXcan.**

| **gene name** | **p-value** | **q-value** |
| --- | --- | --- |
| MRAS | 7.921832e-01 | 8.338770e-01 |
| RPL13 | 5.692429e-03 | 1.897476e-02 |
| RBM6 | 4.596000e-02 | 1.021333e-01 |
| ABO | 6.130292e-01 | 6.811436e-01 |
| ARNT | 1.777651e-01 | 3.112518e-01 |
| RAD52 | 2.084826e-02 | 5.212065e-02 |
| NDE1 | 3.103267e-01 | 4.433238e-01 |
| FHL3 | 1.478354e-04 | 1.478354e-03 |
| DHX58 | 1.831398e-03 | 8.980702e-03 |
| PAX8 | 2.245176e-03 | 8.980702e-03 |
| GPX7 | 1.980598e-01 | 3.112518e-01 |
| CLSTN3 | 9.734249e-01 | 9.734249e-01 |
| NUP85 | 4.435559e-01 | 5.218304e-01 |
| THOC5 | 1.054129e-11 | 2.108258e-10 |
| ATF6B | 7.492175e-03 | 2.140622e-02 |
| ARL3 | 5.758426e-02 | 1.151685e-01 |
| TRIP4 | 5.251234e-04 | 3.500823e-03 |
| USP36 | 3.651942e-01 | 4.564928e-01 |
| ZNF749 | 2.023137e-01 | 3.112518e-01 |
| CENPQ | 3.588139e-01 | 4.564928e-01 |
